# Low-Frequency Components of Skin Nerve Activity and Parasympathetic Influence

**DOI:** 10.64898/2026.12.09.26370096

**Authors:** Matthias Dullaert, Sthira Rao, Shala Lin, Jason Zhang, Anisiia Crowley, Takashi Kusayama, C. Noel Bairey Merz, Po-Tseng Lee, Peng-Sheng Chen, Xiao Liu

**Affiliations:** Department of Cardiology, Smidt Heart Institute, Cedars-Sinai Health Sciences University, Los Angeles, CA, USA; Heart Rhythm Management Center, University Hospital Brussels, Belgium; Division of Cardiovascular Health and Disease, Department of Internal Medicine, University of Cincinnati Medical Center, Cincinnati, OH, USA; Department of Cardiovascular Medicine, Graduate School of Medical Sciences, Kanazawa University, Ishikawa, Japan; Barbra Streisand Women’s Heart Center, Smidt Heart Institute, Cedars-Sinai Health Sciences University, Los Angeles, CA, USA; Department of Internal Medicine, National Cheng Kung University Hospital, College of Medicine, National Cheng Kung University, Tainan, Taiwan

**Keywords:** autonomic nervous system, neuECG, stellate ganglion, vagal nerve activity, Valsalva maneuver, orthostatic intolerance

## Abstract

**Background:** Skin sympathetic nerve activity (SKNA), recorded after high-pass filtering, is commonly used to estimate sympathetic tone. We characterized low-frequency-absent SKNA (LFA-SKNA) bursts and examined their relationship to heart rate changes to test the hypothesis that SKNA can detect parasympathetic influence.

**Methods:** We conducted 3 complementary studies. In Study I, 24-hour ambulatory neuECG recordings from 15 control women and 15 women with chronic orthostatic intolerance were analyzed. SKNA bursts were classified as full-frequency (FF-SKNA, 0.05–500 Hz) or low-frequency-absent (LFA-SKNA, lacking the 0.05–100 Hz component). In Study II, SKNA was analyzed during the Valsalva maneuver (VM) in 7 participants without heart disease. In Study III, recordings from 6 dogs were used to examine the correlation between high-frequency (HF, >150 Hz) and low-frequency (LF, 0.05–100 Hz) stellate ganglion nerve activity (SGNA), and to compare LF subcutaneous nerve activity (ScNA) amplitudes during co-activation with either SGNA or vagal nerve activity (VNA).

**Results:** In Study I, FF-SKNA accounted for 80.0 ± 12.1% of all SKNA bursts and was associated with heart rate (HR) increases (ΔHR) of 6.3 ± 4.1 bpm, while LFA-SKNA accounted for 20.0 ± 12.1% of bursts and was associated with ΔHR of -3.7 ± 3.1 bpm (p < 0.001) before and after the bursts. In Study II, VM strain was associated exclusively with FF-SKNA and HR elevation, whereas VM strain release was associated exclusively with LFA-SKNA and HR reduction (ΔHR = +40.3 ± 19.5 bpm vs −32.1 ± 22.7 bpm; p < 0.001, respectively). In Study III, LF-ScNA amplitudes during VNA co-activation were significantly lower than during SGNA co-activation across all amplitude measures (mean: 4.2 ± 0.7 vs. 8.6 ± 2.9 µV, p = 0.006; maximum: 19.4 ± 5.1 vs. 33.6 ± 8.4 µV, p = 0.002; average peak: 11.7 ± 3.0 vs. 20.3 ± 5.2 µV, p = 0.002). Average SGNA (aSGNA) >150 Hz correlated positively with aSGNA in the 0.05-100 Hz range, supporting the interpretation that LF-SGNA reflects genuine neural activity rather than myopotential artifact.

**Conclusions:** LFA-SKNA appears to be a noninvasive biomarker of cardiac parasympathetic activity, identifiable through ambulatory neuECG recordings.

**Use of Artificial Intelligence:** The authors used ChatGPT (OpenAI), Claude (Anthropic), and Grammarly for language editing, consistency review, and analyses of the TP interval. The authors reviewed the AI-assisted material and take full responsibility for the accuracy and integrity of the final manuscript.

## Introduction

Skin sympathetic nerve activity (SKNA) can be recorded using either microneurography or neuECG.^1,2^ It is generally used as a measure of sympathetic, but not parasympathetic, nerve activity. However, early afterdepolarizations in the pulmonary veins and atrial fibrillation are known to occur during simultaneous activation of both sympathetic and parasympathetic arms of the autonomic nervous system.^3,4^ The inability to interrogate the role of parasympathetic influence has limited the use of SKNA in cardiac arrhythmia research.

To prevent myopotential contamination, both microneurography and neuECG techniques used high-pass filtering to eliminate low-frequency (LF) signals. Microneurography is typically band-pass filtered between 700 Hz and 2000 Hz or between 400 Hz and 3000 Hz.^5^ The neuECG was typically high-pass filtered at 300 Hz or band-pass filtered between 500 and 1000 Hz.^2,6,7^ In dog experiments, we surgically placed closely spaced bipolar electrodes directly on the nerve structure to record nerve activity. Even then, we routinely applied a high-pass filter with a cutoff of at least 150 Hz to ensure the specificity of nerve recordings.^8^ Because none of these techniques recorded LF signals, the physiological significance of the LF component (or absence thereof) has not been evaluated.

Skin is richly innervated by sympathetic nerves. Tracer studies in dogs have documented that the skin sympathetic nerves in the neck and upper thorax primarily originate from the ipsilateral stellate ganglion.^9,10^ Since thoracic skin in either dogs or humans is not known to have any parasympathetic innervation, the SKNA exclusively displays sympathetic nerve activity (SNA). However, we have also made anecdotal observations in dog models that subcutaneous nerve activity (ScNA) recorded directly from subcutaneous nerves may co-activate with either stellate ganglion nerve activity (SGNA) or vagal nerve activity (VNA).^11^ ScNA/VNA co-activation is associated with lower heart rate (HR) than the ScNA/SGNA co-activation. That anecdotal finding suggests that ScNA may also exhibit parasympathetic influence. We have not determined how often this phenomenon occurs in either dogs or in humans. During a recent data analysis session, we serendipitously noted that some human SKNA bursts lack a LF (<100 Hz) component. We also noted that the LF-absent (LFA) SKNA (LFA-SKNA) was associated with a deceleration in HR. In contrast, the full-frequency (FF) SKNA (FF-SKNA) was typically associated with HR acceleration. We therefore hypothesized that the LFA-SKNA is a biomarker for parasympathetic influence. We also hypothesized that, in dog models, ScNA/VNA co-activation is associated with a lower amplitude of low-frequency ScNA signals than the ScNA/SGNA co-activation. We performed a retrospective analysis of existing human and dog ambulatory recordings to test those hypotheses.

## Methods

### Data Sources

***Study I*** was performed using data from a previously published observational study approved by the Institutional Review Board of Cedars-Sinai Medical Center.^12^ We selected for analysis 15 control (no heart disease) participants (33±7 years, all women) and 15 participants with a diagnosis of chronic orthostatic intolerance (COI) (44±17 years, all women). The participants wore a Faros 180 ECG monitor (Bittium, Oulu, Finland) with a sampling rate of 1,000 Hz^7^ for at least 24 hours while ambulatory. We selected one-hour daytime (around 9 AM) and one-hour nighttime (around 9 PM) SKNA recordings for analysis.

***Study II*** was approved by the Institutional Review Board of Indiana University, Indianapolis, Indiana. The data have been used in a previous publication in which 12 control volunteers (32±7 years, 5 women) underwent a cold-water pressure test or a Valsalva maneuver (VM), both of which are known to increase sympathetic tone.^2^ All data were de-identified. The recordings were made using an OctoBioAmp (ADInstruments, Colorado Springs, CO) at sampling rates of 4,000 or 10,000 Hz. We retrieved the SKNA recordings from 7 participants who underwent the VM (blowing into the mouthpiece of a sphygmomanometer to sustain 35 mmHg for 30s) and had good recordings. Data from 30 s before to 30 s after VM were analyzed.

***Study III*** was performed using data obtained from previously published dog experiments.^13^ The protocol was approved by the Institutional Animal Care and Use Committee of Indiana University, and the original data are publicly available through the NIH SPARC program.^14^ Three pairs of bipolar electrodes were placed directly on the left stellate ganglion, the left vagal nerve, and the subcutaneous tissues. They were connected to an implanted D70-EEE radiotransmitter (Data Sciences International, St. Paul, MN) for SGNA, VNA, and ScNA recordings, respectively, at a sampling rate of 1,000 Hz.

### Data analysis

All data analysis was performed with LabChart 8.0 Pro (ADInstruments Inc., Colorado Springs, USA). In ***Study I***, raw signals were bandpass-filtered between 0.05 and 150 Hz to display the ECG and analyze HR. The same signals were bandpass-filtered for SKNA frequencies in the ranges of 0.05-100, 100-200, 200-300, 300-400, and 400-500 Hz. We used a 0.05-100 Hz band-pass filter rather than a 100 Hz low-pass filter to reduce the motion artifacts. Due to a higher sampling rate, we used a 500-1,000 Hz band-pass filter to display SKNA in ***Study II***. The onset and offset of the SKNA bursts were identified using previously reported methods.^6^

In ***Study III***, we manually screened 31 dogs in sinus rhythm before attempting to induce atrial fibrillation. Among them, 6 dogs displayed back-to-back ScNA/SGNA and ScNA/VNA co-activation. These dogs were used for subsequent analysis. To compare the ScNA amplitudes between ScNA/SGNA co-activation and ScNA/VNA co-activation, we manually screened all data (average 80.1 ± 22.3 hours per dog) to identify episodes in which there were back-to-back ScNA/VNA co-activation and ScNA/SGNA co-activation. The close proximity of these two types of activation optimizes the comparisons of the amplitudes. The data were then analyzed to determine the LF component of ScNA during those episodes. **Segment A** is identified when nerve bursts are present in both SGNA and ScNA (>150 Hz) but not in VNA. **Segment B** is identified when nerve bursts are present in both VNA and ScNA (>150 Hz), but not in SGNA. We also filtered the ScNA recordings between 0.05 and 100 Hz to isolate the low-frequency component. Because QRS complexes are also present in the 0.05-100 Hz band and have a much higher amplitude than nerve activity, we used the isoelectric segment of the T-P interval for baseline correction and to quantify the mean amplitude, peak amplitude, and average peak of ScNA. The T-P interval was defined as the interval from the end of the T wave to the onset of the subsequent P wave. Data from multiple TP intervals were averaged to represent that episode. The selected episode was uploaded to Cedars-Sinai ChatGPT (OpenAI) to perform baseline correction and full-wave rectification procedures, and to estimate ScNA mean amplitude (MA), average peak (AP), and maximum peak (MP) amplitude according to the following methods: within each T–P interval, local baseline drift was corrected by comparing the data with an interpolated baseline (the line connecting the median ScNA amplitude of the first and last 10% of samples within each TP segment). The peak and trough of nerve activity were then compared with the interpolated baseline. The resulting baseline-corrected signal was full-wave rectified to determine the absolute values of each deflection. MA of ScNA was calculated as the mean absolute amplitude of all samples within the corrected T-P interval. MP of ScNA was defined as the maximum absolute peak amplitude within the same interval, and AP as the average amplitude of all individual peaks. Because more than one T-P interval was analyzed within an episode, the episode-level mean values were calculated from all selected T-P intervals in that episode. The mean value of each dog was then determined and compared between ScNA/SGNA co-activation and ScNA/VNA co-activation. To test whether myopotentials contributed to the low-frequency signal, we compared the 0.05–100 Hz and >150 Hz SGNA channels. If muscle activity dominated the 0.05–100 Hz band independently of nerve firing, its amplitude would correlate poorly with SGNA >150 Hz and would not differ between periods with and without >150 Hz bursts. We filtered the SGNA using either a 150 Hz high-pass filter (HF-SGNA) or a 0.05-100 Hz band-pass filter (LF-SGNA). To maintain consistency of analysis between SGNA and ScNA, amplitude analyses were restricted to the T–P interval for both signals. Three beats were analyzed per segment. Baseline correction and subsequent signal rectification were performed before measuring the average SGNA amplitudes.

Data were presented as mean ± standard deviation. Paired and unpaired t-tests were used to compare means. A p-value of ≤ 0.05 is considered statistically significant.

## Results

### FF-SKNA and LFA-SKNA (Study I)

In ***Study I***, we identified a total of 851 SKNA bursts (56.7 ± 35.3/participant) in the daytime and 587 (39.1 ± 19.7/participant) at nighttime in the control group. In comparison, there were 956 (63.7 ± 58.0/participant, p=0.693) SKNA bursts in the daytime and 1245 (83 ± 58.4/participant, p=0.010) at nighttime from the COI group. We identified two distinct burst patterns. **Figure 1** shows a typical example. The left panel shows FF-SKNA bursts spanning the entire 0.05-500 Hz frequency range, associated with an increase in HR of 8 bpm from the beat before (red dot) to the beat after (green dot) the bursts. High-frequency nerve activity is contaminating the surface ECG (red arrows). The right panel shows that LFA-SKNA lacked the 0.05-100 Hz frequency component (green arrows), associated with a decrease in HR of -12 bpm. There were no high-frequency signals on the surface ECG, either. In all participants studied, FF-SKNA bursts accounted for 80.0 ± 12.1% of all SKNA bursts and were associated with an HR elevation by 6.3 ± 4.1 bpm. The LFA-SKNA bursts were much less frequent (20.0 ± 12.1%) and were associated with an HR reduction of -3.7 ± 3.1 bpm. We then calculated the ΔHR between beats immediately before and immediately after the bursts (**Table 1**). The ΔHR was significantly higher during FF-SKNA than during LFA-SKNA at all times (all p < 0.001). Nighttime FF bursts were associated with a greater ΔHR in the Control group than in the COI group (p=0.003).

**Figure 1.**
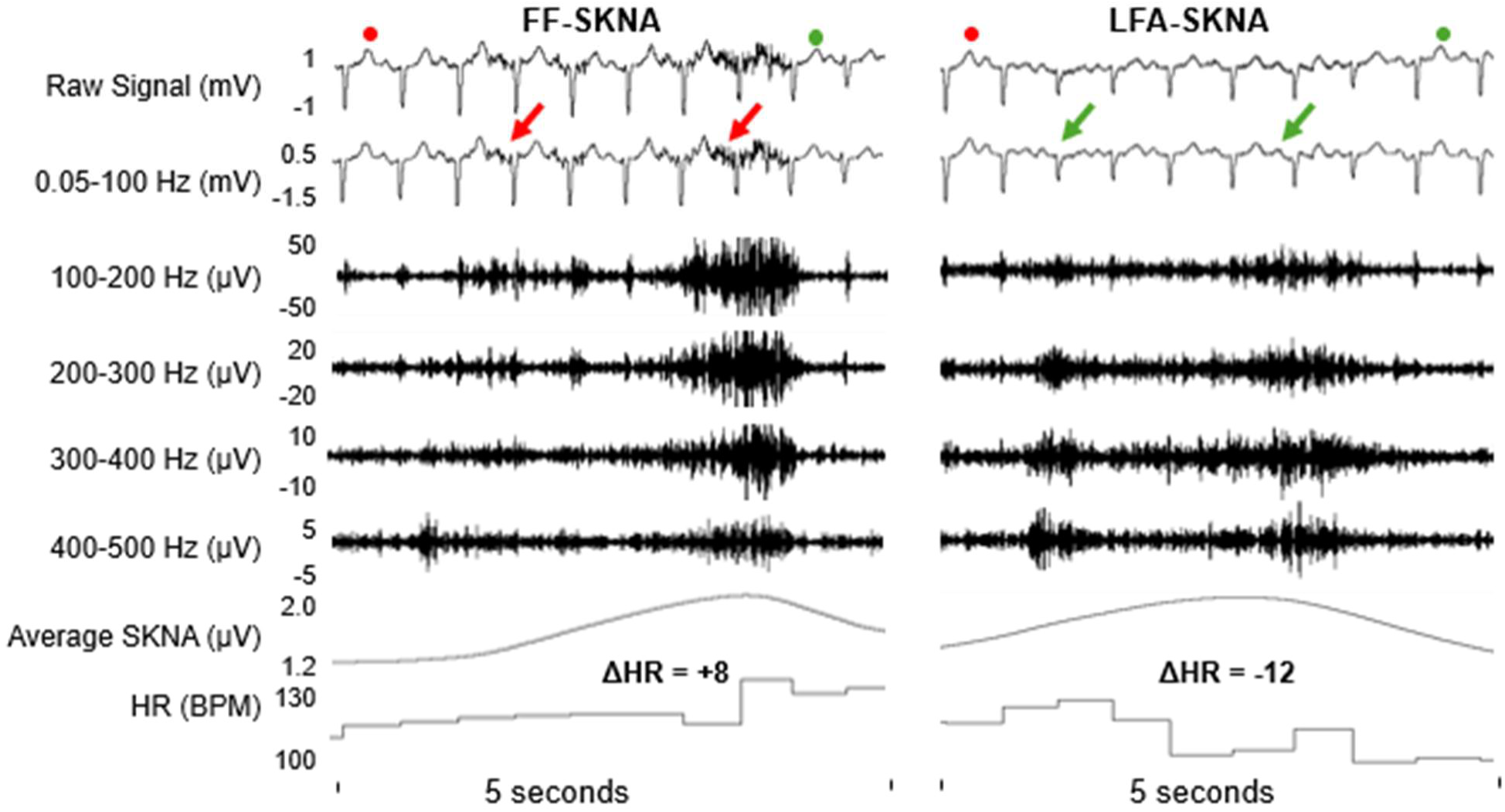
Typical FF (Full Frequency) and LFA (Low-Frequency-Absent) SKNA bursts. HR= Heart rate, with ΔHR being the HR difference between the post- (green dot) and pre-(red dot) burst beat. Red and green arrows show the presence and absence of nerve activity in the 0.05-100 Hz range, respectively. SKNA= Skin Sympathetic Nerve Activity.

**Table 1.** Distribution of burst types and their effects on ΔHR in Study I.

|  | **Daytime** |  |  |  |  | **Nighttime** |  |  |  |  |
|  | **FF-SKNA** |  | **LFA-SKNA** |  | **p-value\*** | **FF-SKNA** |  | **LFA-SKNA** |  | **p-value** |
|  | **%** | **ΔHR (bpm)** | **%** | **ΔHR (bpm)** |  | **%** | **ΔHR (bpm)** | **%** | **ΔHR (bpm)** |  |
|---|---|---|---|---|---|---|---|---|---|---|
| Control | 81.9 ± 15.7 | 6.4 ± 3.4 | 18.1 ± 15.7 | −3.6 ± 2.9 | <0.001 | 84.5 ± 9.7 | 7.4 ± 3.0 | 15.5 ± 9.8 | −4.0 ± 3.5 | <0.001 |
| COI | 78.5 ± 13.3 | 7.5 ± 5.7 | 21.5 ± 13.3 | −4.0 ± 2.1 | <0.001 | 78.7 ± 14.7 | 4.1 ± 3.1 | 21.3 ± 14.7 | −3.0 ± 1.9 | <0.001 |
| p-value** | 0.266 | 0.256 | 0.244 | 0.415 |  | 0.103 | 0.003 | 0.136 | 0.175 |  |

FF-SKNA: full-frequency skin sympathetic nerve activity
LFA-SKNA: low-frequency absent skin sympathetic nerve activity
**\*** P values for ΔHR between FF-SKNA and LFA-SKNA
\*\* P values for control and chronic orthostatic intolerance (COI)

### SKNA patterns during Valsalva maneuver (Study II)

VM is a standardized autonomic and cardiovascular test that produces four characteristic hemodynamic phases (phase 1-4), each associated with distinct sympathetic and parasympathetic (vagal) responses.^15^ SKNA recordings before, during, and after the release of the VM strain from one participant in ***Study II*** are shown in **Figure 2**. The left panel shows a 10-sec recording immediately before VM initiation. An FF-SKNA burst was observed, accompanied by a 12.1 bpm increase in HR. The middle panel includes phase 1 (onset of straining) and phase 2 (continued straining), during which sustained increases in SKNA were observed, accompanied by a significant increase in HR of 41.2 bpm. When the strain was suddenly released, intrathoracic pressure rapidly returned toward normal. Baroreceptors responded by increasing VNA. Two LFA-SKNA bursts were observed after strain release (right panel), associated with decreases in HR of -62.5 and -6.8 bpm, respectively.

**Figure 2.**
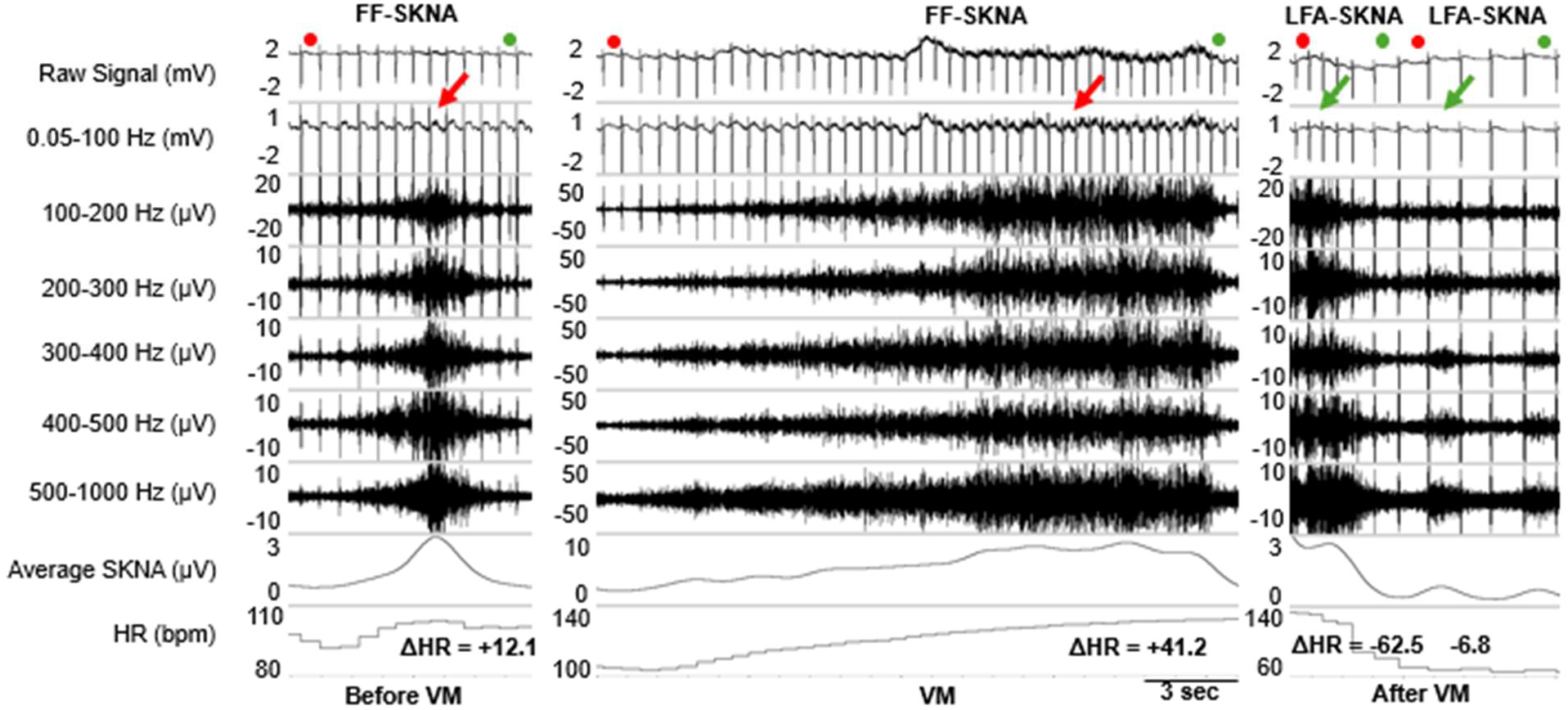
Types of SKNA bursts during the Valsalva maneuver. These 3 panels are continuous tracings. The middle tracing starts with the onset and offset of VM strain. Due to the large size of the SKNA bursts during VM, the vertical scale of the middle panel was compressed. The figure shows typical FF-SKNA bursts (red arrow, left panel) before and during VM (red arrow, middle panel), and two LFA-SKNA bursts (green arrows) after VM release (right panel). HR = heart rate, with ΔHR being the HR difference between the beat immediately after (green dot) and before (red dot) the bursts. SKNA= Skin Sympathetic Nerve Activity. FF-SKNA=Full-frequency SKNA. LFA-SKNA=Low-frequency absent SKNA.

During the 30 sec before the VM in all episodes analyzed, both FF-SKNA and LFA-SKNA patterns were present (62.5% FF, ΔHR 14.6±4.4 vs. 37.5% LFA, ΔHR -9.9 ± 3.3, p<0.001). Only FF-SKNA was observed during VM strain (phases 1 and 2, 29.1 ± 4.8 sec), with an HR increase of 40.3 ± 19.5 bpm, whereas only LFA-SKNA bursts were observed within 30 seconds after strain release (phases 3 and 4), with an HR decrease of -32.1 ± 22.7 bpm (p<0.001).

### ScNA/VNA co-activation is associated with lower amplitudes of LF-ScNA than ScNA/SGNA co-activation

Six dogs exhibited ScNA burst episodes with alternating SGNA and VNA. **Figure 3A** shows ScNA/SGNA co-activation (Segment A) and ScNA/VNA co-activation (Segment B). **Figure 3B** shows the magnified recording of the ScNA and SGNA (bandpass-filtered at 0.05 - 100 Hz) respectively, and the T-P interval. **Figure 3C** illustrates the methods used to calculate ScNA amplitude in the TP segment. The red dashed lines show the interpolated baseline, which is the line between the medians of the first and last 10% of the T-P interval, as indicated by the red boxes. Yellow dots indicate the peak and trough amplitudes of the ScNA samples. The voltage differences between the yellow dots and the interpolated baseline were determined. The waveform was rectified, and the MA, MP and AP of ScNA were calculated. In this example, the amplitudes of low-frequency (0.05-100 Hz) ScNA were higher in Segment A than in Segment B.

**Figure 3.**
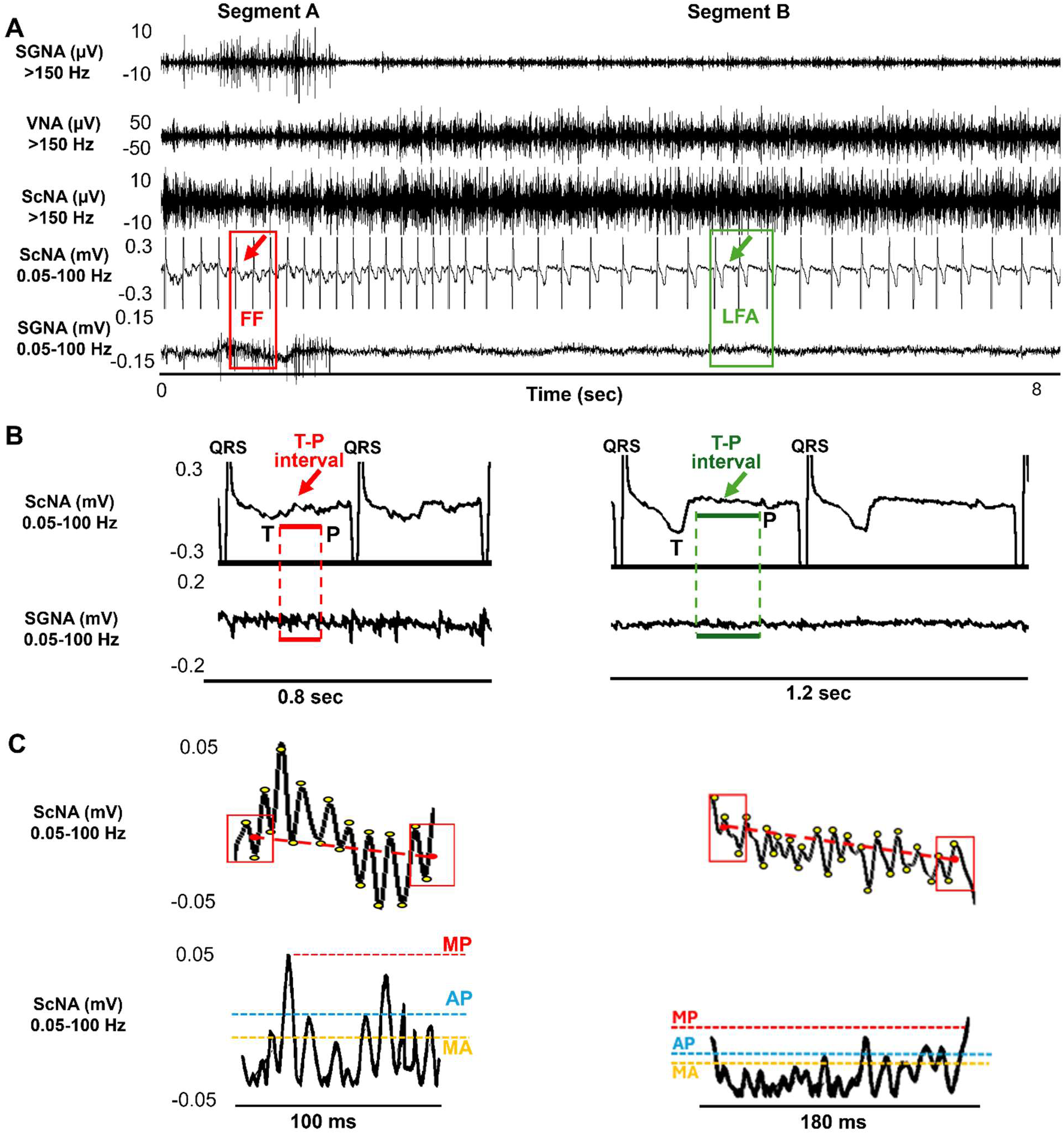
Co-activation of ScNA with SGNA (segment A) and VNA (segment B). A: Segment A shows ScNA/SGNA coactivation (red arrow), while Segment B shows ScNA/VNA coactivation, but no SGNA activity. Red and green arrows indicate the T-P segment that was magnified in Panel B. **B**: The enlarged T-P segment showed higher amplitudes of low-frequency ScNA (top) and SGNA (bottom) in Segment A than in Segment B. **C: Top:** Baseline correction. The red dashed line connects the medians (red dots) of the first and last 10% of the T-P window. The differences between the peaks and troughs of the signals (yellow dots) from the baseline were then determined. **Bottom:** Waveform after rectification. Absolute values were then used as a basis for calculation of mean amplitude (MA), maximum peak (MP), and average peak (AP). The methods used in **Panel C** also apply to calculate average SGNA amplitude. SGNA= Stellate ganglion nerve activity, VNA= Vagal nerve activity, ScNA= Subcutaneous nerve activity, HR= Heart rate.

Of the 6 dogs included in this study, a median of 3 episodes per dog were manually identified as having both ScNA/SGNA coactivation and ScNA/VNA coactivation (range: 3-5 episodes). Each episode contained one Segment A and one Segment B. A total of 233 T-P intervals were analyzed (52.8% Segment A, 47.2% Segment B), with a mean T-P duration of 0.16 ± 0.14 s. The aScNA (measured after high-pass filtering at 150 Hz) in Segment B was smaller than that in Segment A, with a mean difference of 0.5 ± 0.4 µV. The difference was much lower than the difference for activity in the 0.05-100 Hz range (4.4 ± 2.3 µV). This finding indicates that the aScNA difference between Segments A and B was primarily due to the differences in the 0.05-100 Hz range. The summary of the MA, MP, and AP of ScNA is shown in **Table 2**.

**Table 2.**
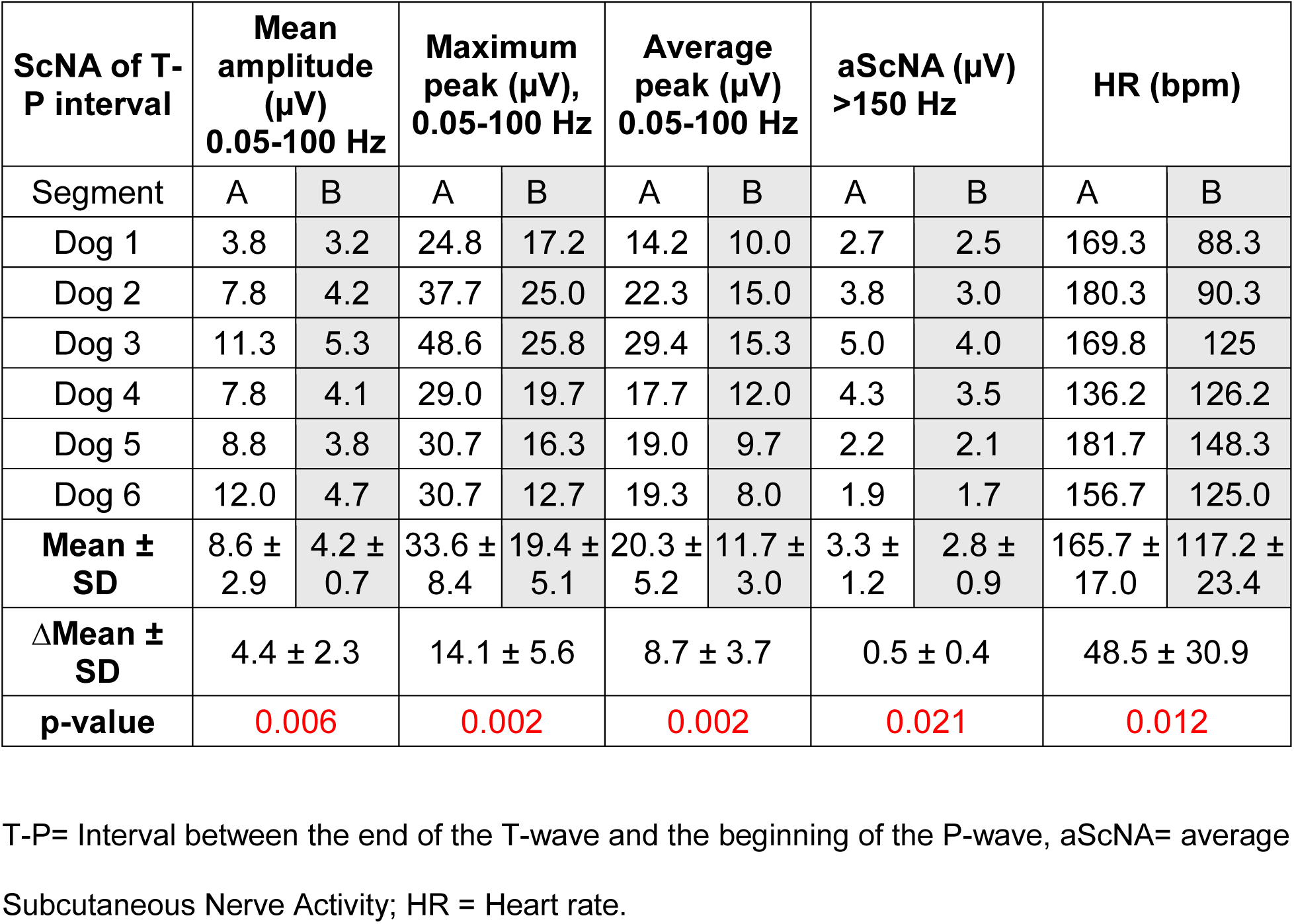
Quantification measurements of 0.05-100 Hz ScNA during Segment A and Segment B in Study III.

| **ScNA of T-P interval** | **Mean amplitude (µV) 0.05-100 Hz** |  | **Maximum peak (µV), 0.05-100 Hz** |  | **Average peak (µV) 0.05-100 Hz** |  | **aScNA (µV) >150 Hz** |  | **HR (bpm)** |  |
| Segment | A | B | A | B | A | B | A | B | A | B |
|---|---|---|---|---|---|---|---|---|---|---|
| Dog 1 | 3.8 | 3.2 | 24.8 | 17.2 | 14.2 | 10.0 | 2.7 | 2.5 | 169.3 | 88.3 |
| Dog 2 | 7.8 | 4.2 | 37.7 | 25.0 | 22.3 | 15.0 | 3.8 | 3.0 | 180.3 | 90.3 |
| Dog 3 | 11.3 | 5.3 | 48.6 | 25.8 | 29.4 | 15.3 | 5.0 | 4.0 | 169.8 | 125 |
| Dog 4 | 7.8 | 4.1 | 29.0 | 19.7 | 17.7 | 12.0 | 4.3 | 3.5 | 136.2 | 126.2 |
| Dog 5 | 8.8 | 3.8 | 30.7 | 16.3 | 19.0 | 9.7 | 2.2 | 2.1 | 181.7 | 148.3 |
| Dog 6 | 12.0 | 4.7 | 30.7 | 12.7 | 19.3 | 8.0 | 1.9 | 1.7 | 156.7 | 125.0 |
| **Mean ± SD** | 8.6 ± 2.9 | 4.2 ± 0.7 | 33.6 ± 8.4 | 19.4 ± 5.1 | 20.3 ± 5.2 | 11.7 ± 3.0 | 3.3 ± 1.2 | 2.8 ± 0.9 | 165.7 ± 17.0 | 117.2 ± 23.4 |
| **ΔMean ± SD** | 4.4 ± 2.3 |  | 14.1 ± 5.6 |  | 8.7 ± 3.7 |  | 0.5 ± 0.4 |  | 48.5 ± 30.9 |  |
| **p-value** | 0.006 |  | 0.002 |  | 0.002 |  | 0.021 |  | 0.012 |  |

T-P= Interval between the end of the T-wave and the beginning of the P-wave, aScNA= average Subcutaneous Nerve Activity; HR = Heart rate.

### Correlation between low-frequency and high-frequency SGNA (Study III)

A limitation of the VM is that the strain may increase the myopotential, thereby contaminating the LF component of the SKNA. To determine whether there are nerve signals between 0.05 Hz and 100 Hz, we analyzed the SGNA recording to assess whether signals in the 0.05 - 100 Hz range correlated with those > 150 Hz. A good correlation would suggest that these LF signals contain nerve activity.

**Figure 3B** shows the magnified recording of the SGNA (bottom), bandpass-filtered at 0.05 - 100 Hz, and the T-P interval, based on **the ScNA 0.05-100 Hz channel above**. Low-frequency SGNA amplitude was significantly higher during Segment A than during Segment B (19.85 ± 11.94 µV vs. 4.68 ± 0.84 µV, respectively; *p* = 0.026). Pearson correlation analysis between SGNA means of mean amplitude in the high-frequency channel (>150 Hz) and the lower-frequency channel (0.05–100 Hz) during Segment A showed *R*² = 0.792 (*p* < 0.05). This correlation was not found in Segment B (*R*² = 0.127; p = 0.488) (**Figure 4**).

**Figure 4.**
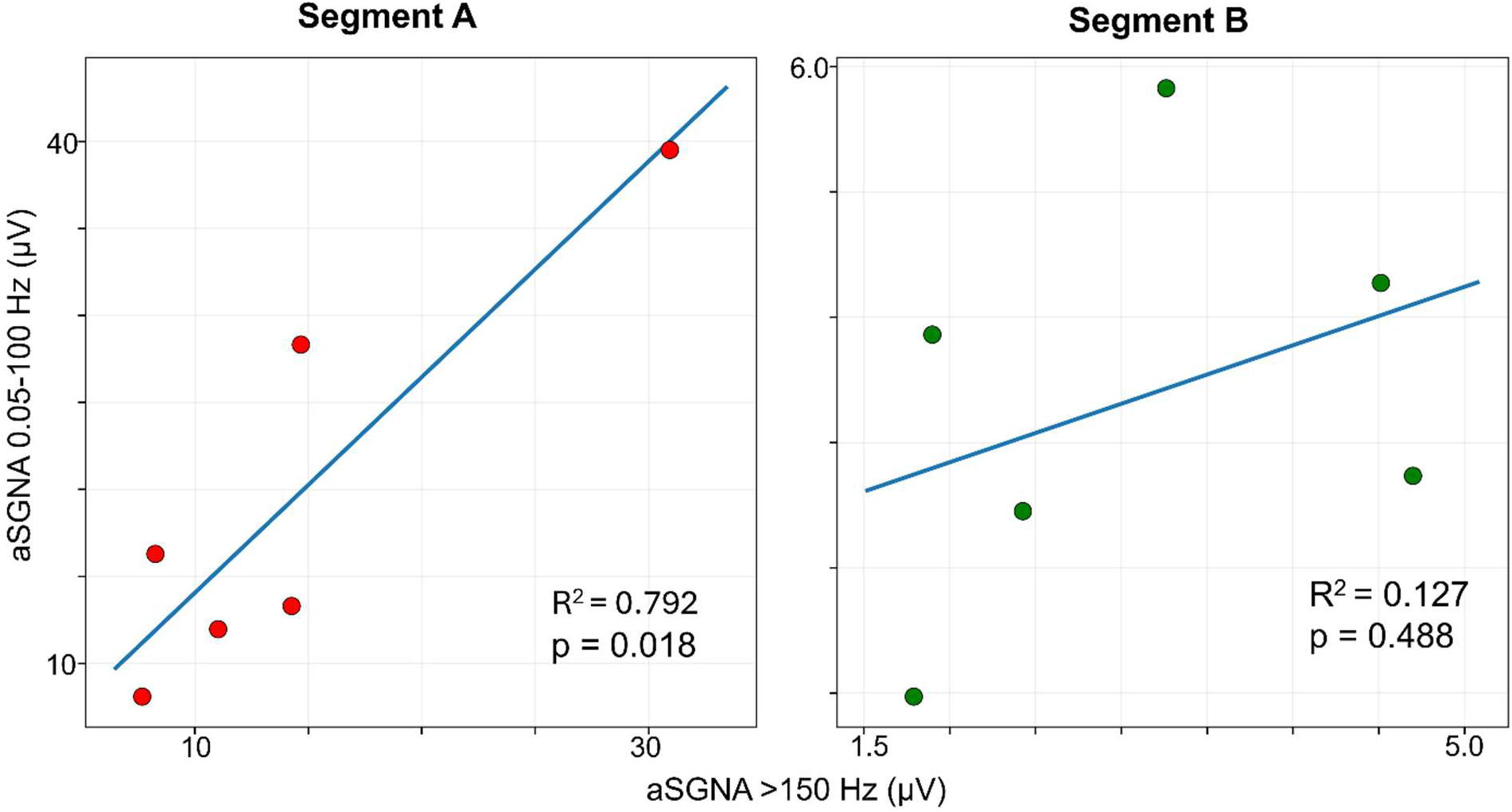
Correlation between average SGNA (aSGNA) amplitudes in the >150 Hz and 0.05–100 Hz frequency bands during Segment A and Segment B. Each point represents one dog’s mean value (n = 6 dogs). A significant positive correlation was observed in Segment A (p<0.05), but not in Segment B, when there were no nerve bursts.

## Discussion

### LFA-SKNA as a biomarker for parasympathetic influence

In the present study, we performed recordings in humans and in animal models using equipment with calibrated voltage measurements. The low-frequency electrical signals were included in the recording. We found that in ambulatory participants, LFA-SKNA bursts were followed by HR deceleration, whereas FF-SKNA bursts were followed by HR acceleration (***Study I***). That pattern was reproduced in the VM, which is known to activate vagal (parasympathetic) responses via baroreflex after VM strain release.^15^ We found that releasing the VM strain was invariably followed by LFA-SKNA (***Study II***). Because we could not directly record human VNA, we analyzed dog data to determine whether ScNA/VNA co-activation is associated with reduced nerve activity relative to ScNA/SGNA co-activation. ScNA was measured by electrodes implanted under the skin. Because subcutaneous tissues are richly innervated by sympathetic nerves, these electrodes likely have direct nerve contact. While most of the ScNA co-activated with SGNA, we also found episodes with back-to-back simultaneous ScNA/VNA and ScNA/SGNA discharges in a minority (6 of 31) of dogs studied. The low-frequency ScNA amplitudes in ScNA/VNA co-activation were much lower than those in ScNA/SGNA co-activation.

In humans, we used ECG patch electrodes to record SKNA from the skin surface. The subcutaneous fat might have further reduced the amplitude of nerve activity, making the low-frequency component even less visible on ECG displayed with a mV vertical scale. We propose that the results of ***Study III*** are consistent with those of ***Studies I and II***. That is, SKNA could be used to estimate both sympathetic and parasympathetic activity from the amplitudes of the LF (<100 Hz) components. These findings suggest a previously unrecognized SKNA burst pattern, which we term LFA-SKNA, is a biomarker for parasympathetic influence.

### Comparison with microneurography recordings

Microneurography is the gold standard for sympathetic nerve recordings.^16^ To increase specificity, the signals were typically band-pass filtered between 700 Hz and 2000 Hz, or between 400 Hz and 3000 Hz.^5^ The amplitudes of the neurogram are measured in arbitrary units. These recording methods exclude all neural activity from the lower-frequency components, and the data cannot be used to determine the absolute amplitudes of neural activity. Because information on low-frequency nerve activity was not collected and amplitudes were not calibrated, microneurography could not be used to assess a correlation between LFA activity and parasympathetic influence.

### Possible myopotential contamination

A technical concern in studying low-frequency nerve activity is spectral overlap with both the ECG and myopotentials. ECG contamination was minimized by restricting analysis to the TP interval, the isoelectric segment between the end of the T wave and the onset of the subsequent P wave. Regarding electromyogram (EMG) contamination, consensus guidelines define the bandwidth of surface EMG signals as approximately 10–500 Hz, with most power concentrated between 20 and 500 Hz.^17^ The 0.05–100 Hz band that defines LFA-SKNA thus overlaps with the lower portion of the surface EMG spectrum, and myopotential contamination cannot be excluded on spectral grounds alone.

However, two lines of evidence argue against this explanation. First, in ***Study II***, LFA-SKNA occurred exclusively during the post-strain release phase of the Valsalva maneuver — a period of muscle relaxation during which EMG activity is at its nadir, not during the sustained straining phase when EMG would be maximal. Second, in ***Study III***, we found a good correlation between LF-SGNA and HF-SGNA. The HF-SGNA was obtained by high-pass filtering of the signal at 150 Hz; thus, it should contain minimal myopotential or ECG signals. A good correlation between the two suggests that the LF-SGNA primarily includes the SGNA rather than myopotential. Taken together, the convergent evidence from three independent datasets — using different recording modalities, subjects, and experimental conditions — supports the conclusion that LFA-SKNA is a genuine neurophysiological signal reflecting parasympathetic influence rather than a spectral artifact of muscle activity.

### Proposed Mechanisms for ScNA/VNA Co-activation

Although sympathetic and parasympathetic outflows are classically described as reciprocal, this model is an oversimplification. Our previous studies in dogs showed that SGNA and VNA in each ambulatory dog have unique collaborative firing patterns.^18^ In a minority of dogs (3 of 12), these two arms of the autonomic nervous system always activate together. The remaining dogs (9 of 12) would have SGNA or VNA activate reciprocally. These data indicate that, while reciprocal activation is more common, it is not exclusively the case in all dogs studied.

Assuming the above observations are applicable to humans, we can propose two possible mechanisms to explain our findings. These two mechanisms are not mutually exclusive. One possibility is central coactivation of both arms of the autonomic nervous system. The rostral ventrolateral medulla (RVLM) is a major source of presympathetic drive involved in cardiovascular regulation, whereas cardiac vagal motoneurons are located in the nucleus ambiguus and receive baroreceptor inputs. Experimental studies have demonstrated that sympathetic and vagal cardiac nerves can be activated simultaneously, including during chemoreceptor reflexes and following stimulation of hypothalamic regions, indicating that their efferent outputs are not necessarily reciprocal. ^19-21^

During episodic vagal bursting, descending central commands may therefore sustain ongoing subcutaneous sympathetic discharge while simultaneously driving vagal efferents to produce the temporal co-activation without invoking any peripheral parasympathetic pathway in the skin. Under this model, the reduction of the low-frequency ScNA component during VNA episodes would reflect a change in the synchrony or firing rate of sympathetic axons imposed by central modulatory influences during heightened vagal tone.^22^ This form of "central gating" of sympathetic discharge might have preserved higher-frequency activity while attenuating the lower-frequency band.

A second mechanism involves afferent signals carried within subcutaneous nerves. Although thoracic subcutaneous nerves are devoid of parasympathetic efferents, they contain somatic sensory afferents that relay information to the dorsal horn and brainstem. Cardiac and thoracic visceral afferents travel partly through somatic pathways and can serve as a common central trigger that simultaneously activates a vagal reflex arc and subcutaneous afferent discharge. In this scheme, what appears as ScNA/VNA co-activation reflects convergent central processing of the same afferent input—rather than a shared efferent pathway—with the afferent signal visible in the subcutaneous recording and the resulting vagal reflex visible in the VNA channel. This interpretation is consistent with the finding that sympathetic nerve fibers are present within the dog and human cervical and thoracic vagus nerve.^23,24^ Complex bidirectional crosstalk between the two divisions at the level of the nerve trunk itself could occur. It is also consistent with our observation that ScNA amplitude and its low-frequency content are attenuated but not abolished during vagal co-activation, which would be expected if central modulation of sympathetic firing patterns—rather than complete withdrawal of sympathetic outflow—is the proximate mechanism. Separating these two possibilities will require experiments that combine selective vagotomy with concurrent recordings from the subcutaneous nerves and stellate ganglia.

### Clinical Significance of a noninvasive, continuous, ambulatory marker of parasympathetic influence

Parasympathetic activity influences cardiovascular risk and symptoms in several settings. Reduced vagal tone is associated with higher mortality and arrhythmia risk after myocardial infarction and in heart failure.^25^ Abnormal vagal activity contributes to atrial fibrillation, bradyarrhythmia, reflex syncope, and orthostatic intolerance.^26-28^ Abnormal autonomic balance is also central to disorders such as postural orthostatic tachycardia syndrome and other forms of orthostatic intolerance.^29^ Therapies that target the autonomic nervous system, including vagal nerve stimulation, ganglionated plexus ablation, and renal denervation, are increasingly used to manage arrhythmias.^30^ Parasympathetic nerve activity is, however, difficult to measure in daily life. Heart rate variability is noninvasive and widely available, but it is an indirect measure influenced by sinus node function, respiration, posture, heart rhythm, and sympathetic tone.^31^ Baroreflex sensitivity testing and pharmacological blockade require laboratory provocation, and direct vagal nerve recording is invasive.^32^ A noninvasive, continuous, ambulatory marker of parasympathetic influence would provide a tool to determine the mechanisms of human arrhythmogenesis in greater detail.

### Limitations

First, burst classification in ***Studies I and II*** was performed manually, a subjective process that may not be completely reproducible. Nevertheless, the LFA-SKNA is generally associated with a clean baseline on the ECG TP segment. The FF-SKNA typically produces high-frequency baseline activity on the raw signal that is hard to miss. Second, we have no direct recordings of the vagus nerve in humans. Third, ***Study I*** included only women, and ***Study II*** included only 7 participants due to the study’s retrospective design. However, while these studies have different methodologies and subjects, the findings were consistent. The consistent findings of these 3 independent protocols strengthened the conclusions of this study.

## Conclusion

LFA-SKNA bursts were associated with bradycardia and were also observed after VM strain release when vagal tone is elevated. Direct nerve recordings in dogs confirmed that the low-frequency component of ScNA is attenuated when it co-activates with VNA rather than with SGNA. LFA-SKNA may serve as a noninvasive biomarker of parasympathetic influence, enabling a single ECG patch recording to estimate both sympathetic and parasympathetic modulation.

## Data Availability

The canine nerve recordings analyzed in Study III are publicly available through the NIH SPARC program (reference 14). The human recordings from Studies I and II are not publicly available to protect participant privacy, but de-identified data and analysis materials are available from the corresponding author upon reasonable request

## Acknowledgments

Dr. Matthias Dullaert is a Cabeaux-Jacobs Fellow supported by the Belgian American Educational Foundation and reports a specialization loan from the Fernand Lazard Foundation. This study was also supported in part by National Institute of Health grants R01HL139829, R01HL146158, and U54AG065141; the American Heart Association grant 26BIPA1622610; Cedars-Sinai Center for Research in Women’s Health Science (CREWHS) and the Burns & Allen Chair in Cardiology Research; the Barbra Streisand Women’s Cardiovascular Research and Education Program; and the Linda Joy Pollin Women’s Heart Health Program, Cedars-Sinai Medical Center, Los Angeles, California.

